# Eliminating Congenital Syphilis by 2030: Scenario Modeling to Inform Policy

**DOI:** 10.64898/2026.12.15.26370429

**Authors:** Brent Strong, Margo Wheatley, Elizabeth M. Dufort, Natalie M. Linton, Ritesh Sivakumar, Stephen Contag, Horacio A. Duarte, Tomás M. León, Lindsey Erickson, M. Elizabeth Gyllstrom, Eva A. Enns

**Author notes:** **Corresponding Author:** Eva Enns, 420 Delaware St SE MMC 729 Mayo, Minneapolis, MN 55455.

## Abstract

Congenital syphilis (CS) has risen sharply in the U.S. We used a model to estimate the prevention and treatment improvements needed to eliminate CS cases in Minnesota by 2030. CS elimination could only be achieved with dramatic reductions in community syphilis rates; improving syphilis treatment completion during pregnancy was insufficient.

## INTRODUCTION

Syphilis is a sexually transmitted bacterial infection. Untreated infection during pregnancy may be transmitted to the fetus, which can lead to congenital syphilis (CS). CS is associated with severe fetal outcomes, including stillbirth, neonatal death, skeletal deformities, and lifelong neurological impairment. Timely treatment substantially reduces CS risks. For early (primary, secondary, early non-primary/non-secondary) syphilis infections, treatment during pregnancy consists of one intramuscular benzathine penicillin G dose. For late-latent/unknown duration syphilis, treatment consists of three doses of benzathine penicillin G, each seven days apart.^1^

In recent years, both syphilis and CS rates have risen substantially across the United States. Between 2020 and 2024, national syphilis rates increased from 40 to 56 per 100,000 people and CS rates increased from 60 to 110 per 100,000 live births.^2^ Historically, Minnesota had a low CS burden, with zero to two CS cases annually between 2006 and 2015. However, since 2015, CS cases have increased substantially, reaching a record high of 30 in 2025.^3,4^ This sharp increase triggered the establishment of a state Congenital Syphilis Review Board (CSRB) in 2019, tasked with addressing the rising burden of CS with the goal of once again achieving zero CS cases in Minnesota. To support the goal of elimination, we adapted a published model^5^ to identify the conditions necessary to achieve zero CS cases in Minnesota by 2030.

## METHODS

Our model consisted of two main steps. In the first step, we formulated scenarios in which syphilis rates among females of reproductive age (15-44) were assumed to change at a constant, deterministic rate for the next five years (2026-2030). Example scenarios included rates increasing by 20% per year, rates staying flat, and rates declining by 20% a year, among others. This allowed us to examine the predicted trajectory of CS cases in a wide range of possible futures. In the second modeling step, the projected number of females of reproductive age with both stages of syphilis were entered into a probabilistic simulation model, separately for each scenario. In this model, females of reproductive age with syphilis had a chance of becoming pregnant, of failing to complete adequate treatment if pregnant, and of giving rise to a CS case, depending on their treatment status. Adjustments were also made to correctly allocate cases to a given year (e.g., pregnancies beginning in December would give rise to a CS case the following year).

The model reflected two sources of uncertainty: uncertainty about the true value of inputs and uncertainty arising from random chance even when true inputs were known. Our inputs were estimated using Bayesian methods from data provided by the Minnesota Department of Health. The estimated probability of pregnancy among women of reproductive age with syphilis was 14% (95% credible interval [CrI]: 13%–16%) based on historical data from 2019-2023. Estimated treatment completion rates were 95% (CrI: 90%–98%) for early syphilis and 39% (CrI: 33%–45%) for late-latent/unknown duration syphilis, based on historical data from 2019 to 2024. The lower treatment rate in the latter group reflects the challenges of completing three weekly doses. If adequate treatment was given during pregnancy, the model assumed there was still a 7% chance (CrI: 2%-16%) of giving birth to an infant with CS signs, based on cases observed in Minnesota from 2023-2024.^3^ To further examine this assumption, we repeated the analysis with this probability fixed at 3.5%, reflecting the findings of a 2022 analysis of 3,761 CS cases in the U.S.^6^ All infants born after inadequate treatment during pregnancy were considered CS cases (including stillbirths), consistent with published case definitions.^7^

### Congenital Syphilis Elimination Scenarios

We used the model to estimate the amount by which syphilis rates among females of reproductive age would need to decline annually from 2025 rates to achieve CS elimination. In 2025, syphilis rates among females of reproductive age were 18 per 100,000 for early stage and 21 per 100,000 for late latent/unknown duration infections.^4^ CS elimination was evaluated under two treatment scenarios. The first scenario assumed historical treatment completion rates (95% for early and 39% for late-latent/unknown duration syphilis). The second scenario assumed an optimistic treatment completion rate of 95% for late-latent/unknown duration cases, matching completion rates observed in early cases.

We performed 2,000 model simulations. CS elimination was defined as the probability of observing zero CS cases exceeding 50% by 2030. This definition was relaxed in sensitivity analyses that considered CS “eliminated” when the probability of observing two or fewer CS cases exceeded 50% by 2030. To evaluate the performance of our model, we checked the accuracy of predictions of historical CS cases given the observed case rated among females of reproductive age. The model was coded in R (version 4.1.3), and generative AI was used to assist with writing the analysis code. AI outputs were reviewed and verified by the authors.

## RESULTS

The observed CS cases in Minnesota for 2018 to 2025, the model’s predicted number of CS cases for 2018 to 2025, and predicted trajectories of CS cases in different rate change scenarios for 2026 to 2030 are shown in Figure 1. To eliminate CS cases by 2030 assuming historical probabilities of treatment completion, the syphilis rate among females of reproductive age would need to be reduced by 55% annually in Minnesota. This means syphilis rates would need to decrease from 18 for early and 21 for late-latent/unknown duration (2025 rates) to less than 0.5 per 100,000 for both stages by 2030. In analyses that relaxed the definition of CS elimination to only two cases per year, 40% annual reductions were still required (Figure 2).

**Figure 1.**
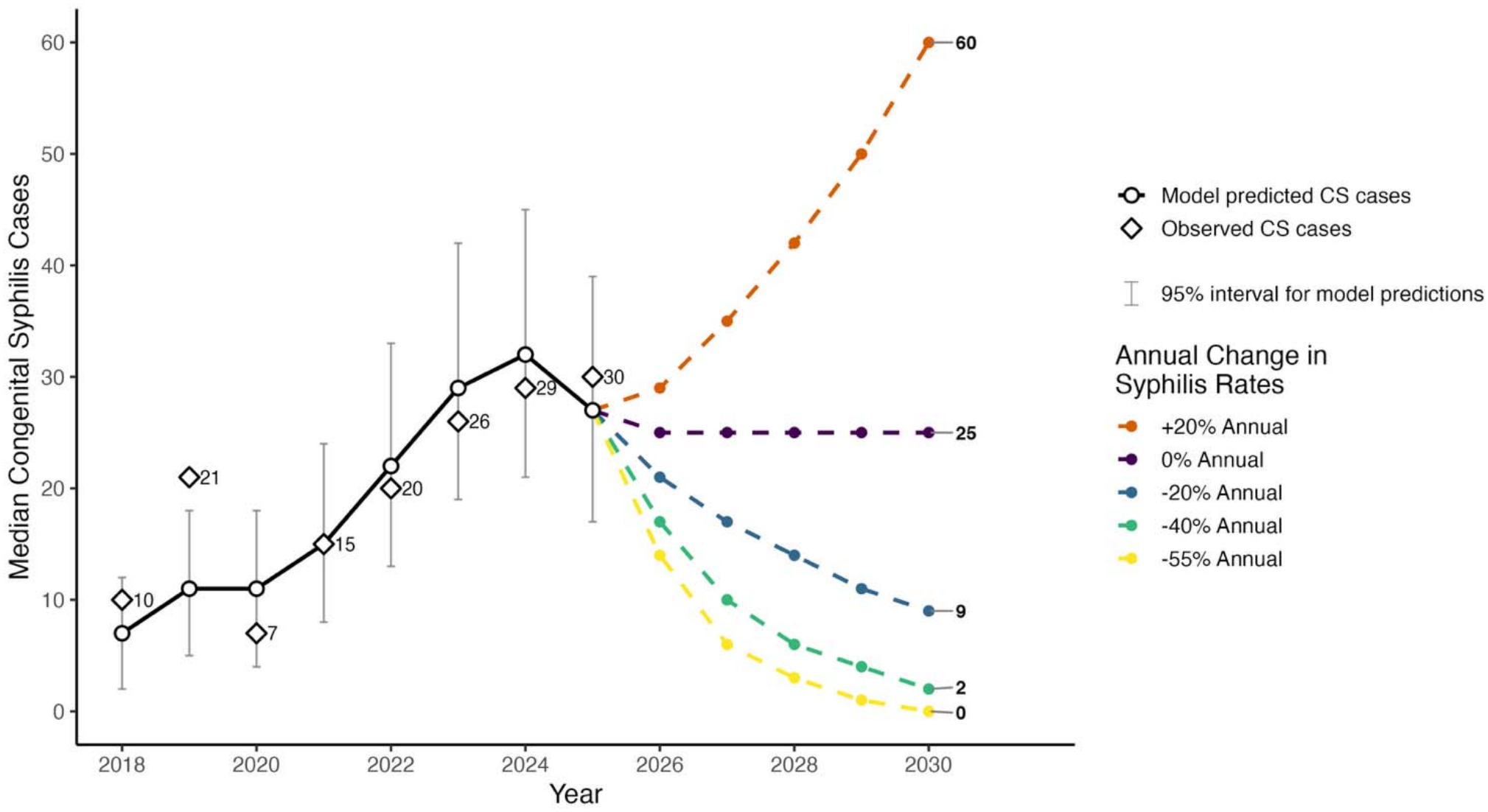
Observed and predicted congenital syphilis cases, with predicted trajectories from 2025-2030 under historical treatment completion rates and different scenarios of changes in syphilis rates among females of reproductive age (15-44 years).

**Figure 2.**
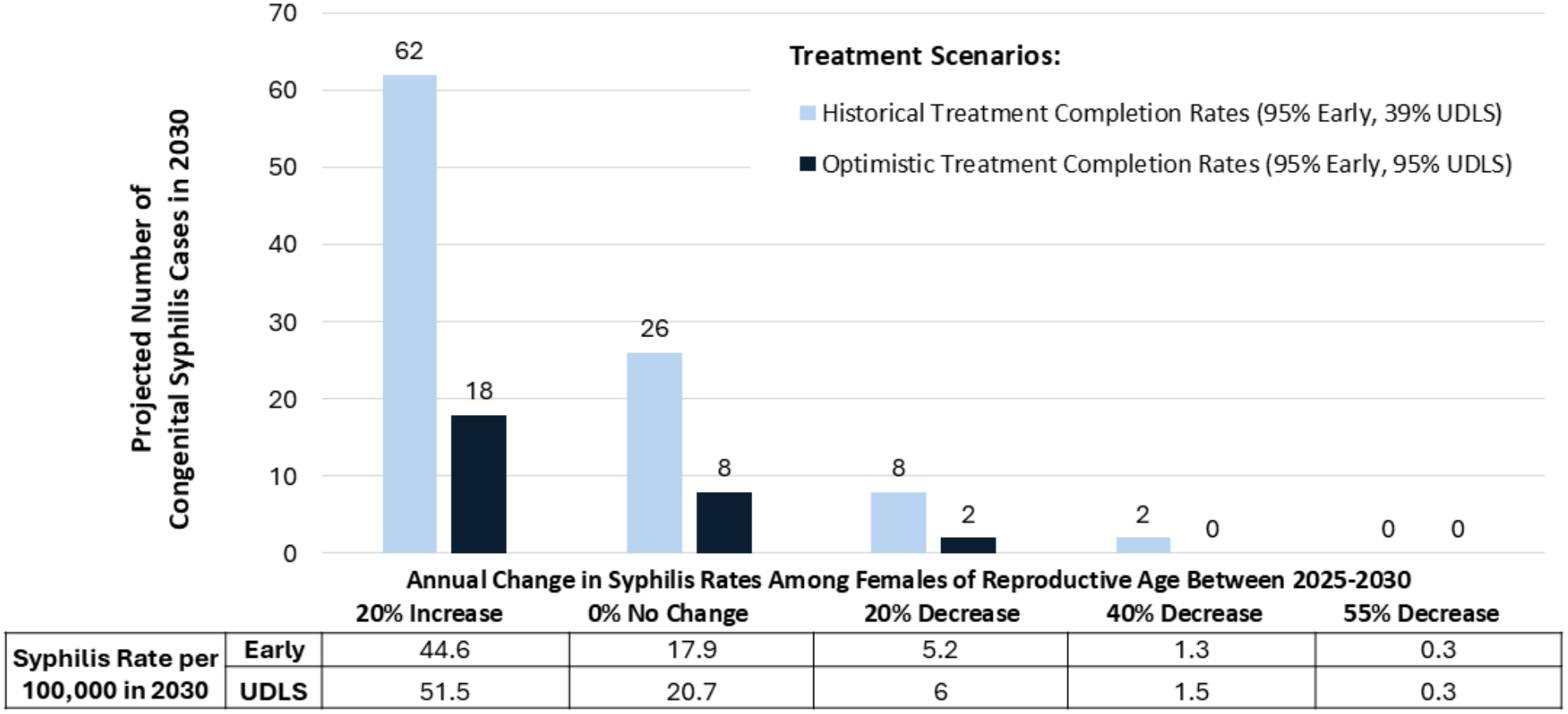
Predicted number of congenital syphilis cases in 2030 under different scenarios of treatment completion and changes in syphilis rates among females of reproductive age (15-44 years). The table below the chart reports the rates of syphilis per 100,000 among females of reproductive age in 2030 in each of the annual percent change scenarios. UDLS: Unknown duration/late-latent syphilis.

In the optimistic scenario in which treatment completion rates were 95% for both early and late-latent/unknown duration cases, syphilis rates among females of reproductive age would need to decline by 40% annually to a rate of less than 2 per 100,000 to eliminate CS cases in Minnesota by 2030 (Figure 2). To achieve a median of two CS cases per year, rates among reproductive aged females would need to decline 20% annually in this optimistic scenario.

Finally, in the sensitivity analysis that assumed only 3.5% of fully treated pregnancies give rise to a CS case, the rate reductions necessary to achieve in the historical treatment scenario were virtually unchanged. In the optimistic treatment scenario, the necessary annual reduction for elimination was 35% instead of 40% per year.

## DISCUSSION

This model-based analysis demonstrated that eliminating CS in Minnesota, assuming historical treatment completion rates, would require substantial reductions in syphilis among females of reproductive age. When syphilis treatment completion rates for late-latent/unknown duration cases were dramatically improved to 95% from 39%, elimination required smaller but still very large reductions in the underlying rate of syphilis. These findings highlight the importance of implementing multi-pronged, population-level interventions aimed at reducing community syphilis transmission to complement efforts that support treatment completion for already infected pregnant women. Potential interventions include more widespread and routine syphilis screening and partner outreach and treatment.^8^ Results from this study informed Minnesota’s Congenital Syphilis Review Board’s 2026 Recommendations to Reach Elimination.^9^

Although these results are specific to Minnesota, we expect our findings would generalize to many other U.S. states due to similar trends observed in syphilis rates. From 2018 to 2023, the median change across all 50 states was a 250% increase in syphilis rates among females of reproductive age.^10^ While lack of timely testing and adequate treatment during pregnancy were found to contribute to the majority of missed opportunities to prevent CS in the U.S.,^6^ our analysis showed CS cases will continue to occur if rising syphilis rates are not addressed in females of reproductive age and the general population. Of particular concern are elevated rates of late-latent/unknown duration syphilis for which adequate treatment is more challenging to achieve given the need for three doses each one week apart. From 2018 to 2023, the median increase across states was 390% in the late-latent/unknown-duration rate^10^ In our model, most CS cases arose from late-latent/unknown-duration infections.

Our model generally showed good performance in predicting CS cases from observed syphilis rates among females of child-bearing age from 2018 to 2025. For all but one year, observed CS cases fell within the model’s 95% uncertainty intervals. Thus, we expect our predictions of CS cases under the various rate change scenarios to be accurate, assuming historical patterns continue. Moreover, the model predicted that a rate of 0.3 per 100,000 for early syphilis is necessary to achieve elimination. In 2007 and 2008 when there were zero CS cases in Minnesota, rates of early syphilis were 0.2 and 0.5 per 100,000, respectively (late-latent/unknown duration rates are not available).^10^ It is important to note, however, that simplifying assumptions were made: for example, treatment and pregnancy probabilities were assumed to be the same for a 15-year-old and a 44-year-old. Model inputs were also parameterized from limited data, and CS case projections were based on deterministic scenarios. While these are limitations, our results still provide useful insights. Future modeling work could evaluate transmission dynamics and the impact of male reproductive age syphilis rates on CS, consider the impact of syphilis screening intervention uptake, incorporate costs and economic analyses, and more formally evaluate the generalizability of results for other jurisdictions.

## Author Contributions

Conceptualization (all authors), analysis (B.S., M.W., R.S., E.A.E.), writing—original draft (B.S., M.W.), writing—review and editing (all authors), funding (E.A.E.)

## Data Availability

Data and analytic code have been made available at: https://github.com/MADM-C/cs_minnesota. Generative AI was used to assist with writing the analysis code, and AI outputs were reviewed and verified by the authors.

